# Complete Lesion Coverage Versus Partial Lesion Coverage with the Esprit Bioresorbable Scaffold in Critical Limb Threatening Ischemia: A Real-World Analysis

**DOI:** 10.64898/2026.12.14.26370486

**Authors:** Prakash Krishnan, David Song, Arthur Tarricone, Raman Sharma, Karthik Gujja, Vishal Kapur, Pavan Gadhe, Michelle Lin, Ajith Rao, Serdar Farhan, Alfio Carroccio, Srinivas Tummala, Lawrence A. Lavery, George Chrysant, Jose Wiley, Steven Kum

**Affiliations:** Mount Sinai Fuster Heart Hospital, New York, NY; Department of Orthopedics, University of Texas at San Antonio, San Antonio, TX; Department of Cardiology, Lenox Hill Hospital, Northwell Health, NY; Department of Surgery, Lenox Hill Hospital, Northwell Health, NY; Strategic Cardiovascular Partners; Department of Cardiology, INTEGRIS Baptist Medical Center, Oklahoma City, OK; Department of Cardiology, Tulane Universtiy, New Orleans, LA, USA; Department of Surgery, Changi General Hospital, Singapore

## Abstract

**Background:** Complete Lesion Coverage vs. Partial Lesion Coverage using bioresorbable scaffolds in complex, below-the-knee (BTK) disease has not been studied.

**Objectives:** To evaluate the real-world outcomes of Complete Lesion Coverage versus Partial Lesion Coverage using the Esprit bioresorbable scaffold in patients with chronic limb-threatening ischemia.

**Methods:** This retrospective analysis evaluated 401 consecutive patients with Rutherford 5 chronic limb-threatening ischemia (CLTI) who underwent infrapopliteal intervention. Patients were stratified into complete lesion coverage (CLC; n=283) versus partial lesion coverage (PLC; n=118) utilizing the Esprit scaffold. The primary endpoint was 2-year primary patency. Secondary endpoints included clinically driven target lesion revascularization (CD-TLR), wound healing, and major amputation.

**Results:** The Complete lesion coverage (CLC) (lesion length: 191.1 ± 58.6 mm) group demonstrated significantly higher 1-year (79.2% vs. 64.4%; p=0.002) and 2-year (68.2% vs. 49.3%; p=0.007) primary patency compared to the PLC (lesion length: 197.4 ± 62.5 mm) group. At 2 years, CD-TLR was significantly lower in the CLC cohort (20.1% vs. 31.4%; OR 0.55, 95% CI: 0.34–0.90, p=0.020). However, rates of wound healing (75.0% vs. 65.8%; p=0.166) and major amputation (10.6% vs. 15.3%; p=0.237) at 2 years did not differ significantly between the groups.

**Conclusions:** In Rutherford 5 patients with complex BTK disease, complete lesion coverage was associated with significantly higher primary patency and lower CD-TLR compared with partial lesion coverage.

**Condensed Abstract:** This retrospective study evaluated 401 Rutherford Category 5 patients undergoing infrapopliteal intervention to compare complete lesion coverage versus partial lesion coverage using the Esprit bioresorbable scaffold. Complete lesion coverage (n=283) significantly improved 1-year and 2-year primary patency compared to partial lesion coverage (n=118). Additionally, complete lesion coverage resulted in a significantly lower 2-year clinically driven target lesion revascularization rate (20.1% vs. 31.4%, p=0.020). Two-year wound healing and major amputation rates were comparable. Complete scaffolding may optimize vessel patency and durability in Rutherford 5 patients with infrapopliteal disease.

## Introduction

The global burden of diabetes and CLTI continues to rise, leaving patients to face extraordinarily high rates of major amputation and cardiovascular mortality (1,2). While surgical bypass with an adequate great saphenous vein has traditionally served as the clinical benchmark for limb salvage (3), endovascular interventions are increasingly utilized as a first-line therapy for infrapopliteal (below-the-knee, BTK) disease (4–8).

However, the anatomical complexities of BTK disease present formidable challenges. Conventional plain balloon angioplasty is historically limited by high rates of elastic recoil, flow-limiting dissections, and rapid early restenosis, particularly in heavily calcified, multilevel infrapopliteal lesions (6,9–11).

While permanent metallic stenting is a proven approach in the management of coronary artery disease, its application in infrapopliteal arteries remains fraught with challenge. The lack of an FDA-approved drug-eluting stent for BTK disease, combined with the inherent limitations of metallic scaffold fracture and the potential loss of future surgical bypass targets, has prompted the search for alternative approaches.

The landmark LIFE-BTK trial recently established the superiority of the everolimus-eluting bioresorbable Esprit scaffold over standard angioplasty, demonstrating significant improvements in primary patency and marked reductions in target lesion revascularization (12,13). Despite these results, the mean lesion lengths evaluated in the pivotal LIFE-BTK study were relatively short, leaving a critical gap in data on the scaffold’s performance in the longer, more complex lesions routinely encountered in daily practice. Although the instructions for use (IFU) recommend complete lesion coverage, no data exist on whether partial lesion coverage combined with standard-of-care vessel preparation is effective in these patients. As interventionists tackle these extensive real-world anatomies, this critical procedural variable remains underexplored. It is unknown whether achieving complete lesion coverage (scaffolding from healthy-to-healthy tissue) is required to secure long-term success, or whether partial lesion coverage scaffolding is sufficient when combined with standard-of-care vessel preparation devices.

To address this gap, this study evaluates the real-world outcomes of Rutherford Category 5 patients treated with the Esprit bioresorbable scaffold. By directly comparing complete lesion coverage versus partial lesion coverage strategies, we aim to determine whether the extent of scaffolding influences long-term anatomic patency, target lesion revascularization, and the ultimate clinical endpoints of wound healing and limb salvage.

## Methods

This retrospective analysis evaluated consecutive all-comers enrolled from an ongoing prospective registry at the Mount Sinai Health System. This study specifically included patients presenting with chronic limb-threatening ischemia (CLTI) and Rutherford class 5 tissue loss who underwent treatment of the infrapopliteal arteries (anterior tibial, posterior tibial, tibioperoneal trunk, or peroneal arteries) utilizing FDA-approved devices, including the Esprit BTK system (Abbott Vascular). Prior to intervention, all patients underwent preprocedural clinical wound assessments and diagnostic testing, including ankle-brachial index (ABI) and duplex ultrasound, per institutional protocols and international diabetic foot and peripheral artery disease guidelines (14–16).

### Procedural Details and Follow-up

Endovascular interventions were performed according to standard of care, with procedural decisions, including treatment modality, lesion crossing, vessel preparation, and scaffolding, left to the discretion of the treating physician. Significant inflow lesions (≥50% stenosis) were successfully treated using standard-of-care modalities, as confirmed by angiographic assessment, prior to treating the target infrapopliteal lesion. Successful vessel prep, complete lesion coverage was performed landing the scaffold according to the IFU instructions from healthy to healthy vessel, avoiding any potential for geographic miss. When partial lesion coverage was performed, operators considered vessel preparation acceptable in segments without flow-limiting dissection or significant recoil (<30%), placing scaffolds only in focal segments failing these criteria instead of covering the entire lesion. All angiograms and catheterization reports were independently reviewed to extract data regarding the target lesion, lesion length, morphology, runoff vessels, and vessel preparation strategies. Patients were subsequently stratified into two cohorts based on operator utilization of the scaffold: complete lesion coverage (CLC) (defined as complete scaffold coverage of the entire lesion) versus partial lesion coverage (PLC) (defined as incomplete scaffold coverage of the lesion).

Post-procedural wound care was managed collaboratively by vascular surgery and podiatry according to the standard of care. Clinical follow-up consisted of telephone consultations and in-person encounters, with duplex ultrasound evaluations conducted at 3 to 6 months, as well as at 12 and 24 months, per institutional protocol.

### Endpoints

The primary endpoint of this study was primary patency at 2 years, assessed by duplex ultrasound and defined as freedom from restenosis, with restenosis defined as a peak systolic velocity ratio (PSVR) of 2.0 or greater relative to the proximal normal adjacent segment. Secondary endpoints included clinically driven target lesion revascularization (CD-TLR) during the follow-up period, wound healing (defined as 100% epithelialization of the target wound), and major amputation (defined as any amputation above the ankle).

### Statistical Analysis

Continuous baseline and procedural variables were summarized as means with standard deviations and compared between the complete lesion coverage and partial lesion coverage cohorts using independent t-tests or Mann-Whitney U tests as appropriate. Categorical variables were reported as frequencies with percentages and compared using Fisher’s exact tests. To assess the impact of the coverage strategy on longitudinal clinical outcomes, odds ratios (ORs) with 95% confidence intervals (CIs) were calculated, utilizing the partial lesion coverage group as the reference. Multivariable logistic regression was used to adjust for baseline and procedural characteristics. A two-sided *p*-value of less than 0.05 was considered to indicate statistical significance. All statistical analyses were performed using Stata Version 19 (StataCorp, College Station, TX).

## Results

From an initial cohort of 401 consecutive procedures performed on patients with Rutherford Category 5 tissue loss, complete lesion coverage (CLC) was achieved in 283 cases (70.6%), while a partial or lesion coverage (PCL) strategy was utilized in 118 cases (29.4%). Baseline and procedural characteristics are depicted in Table 1. There were no significant differences between the CLC and PLC groups with regard to age, sex, rates of current smoking, diabetes mellitus, chronic kidney disease, Toe-brachial index (TBI), or history of previous PAD revascularization and amputation. Target lesions were located in 140 cases (34.9%) in the anterior tibial artery, 115 cases (28.7%) in the posterior tibial artery, and 146 cases (36.4%) in the tibioperoneal trunk or peroneal artery, with no significant differences in distribution between the CLC and PLC groups. Procedurally, there were no statistical differences in the rates of chronic total occlusion, lesion length, reference vessel diameter, or degree of calcification between the two cohorts. However, both the total number of scaffolds used and the total scaffold length were significantly higher in patients in the CLC group compared to the PCL group (Table 1).

**Table 1.** Baseline Demographics & Clinical Characteristics.

| **Characteristic** | **Full Coverage (N=283)** | **Partial/Spot Coverage (N=118)** | **P-Value** |
|---|---|---|---|
| Age (years) [Mean ± SD] | 73.2 ± 8.3 | 72.2 ± 7.6 | 0.274 |
| Sex [Female / Male] | 94 (33.2%) / 189 (66.8%) | 53 (44.9%) / 65 (55.1%) | 0.036 |
| Race/Ethnicity [Black / Latino / White] | 85 (30.0%) / 156 (55.1%) / 42 (14.8%) | 35 (29.7%) / 65 (55.1%) / 18 (15.3%) | 0.993 |
| Diabetes [Yes] | 223 (78.8%) | 88 (74.6%) | 0.428 |
| CKD [Yes] | 109 (38.5%) | 55 (46.6%) | 0.164 |
| Smoking History [Current/Former] | 160 (56.5%) | 73 (61.9%) | 0.382 |
| Rutherford Baseline [5] | 283 (100%) | 118 (100%) | 1.000 |
| WIfI Stage [1 / 2] | 110 (38.9%) / 173 (61.1%) | 43 (36.4%) / 75 (63.6%) | 0.726 |
| Lesion Location (Target Vessel) [Anterior tibial / Peroneal / Posterior tibial / Tibioperoneal trunk + tibial] | 100 (35.3%) / 63 (22.3%) / 88 (31.1%) / 32 (11.3%) | 40 (33.9%) / 30 (25.4%) / 27 (22.9%) / 21 (17.8%) | 0.170 |
| CTO Presence [Yes] | 188 (66.4%) | 85 (72.0%) | 0.327 |
| PACSS Calcium Score [2 / 3 / 4] | 38 (13.4%) / 126 (44.5%) / 119 (42.0%) | 14 (11.9%) / 56 (47.5%) / 48 (40.7%) | 0.838 |
| Toe Pressure (mmHg) [Mean ± SD] | 30.8 ± 7.9 | 32.5 ± 8.1 | 0.051 |
| TBI Baseline [Mean ± SD] | 0.3 ± 0.1 | 0.3 ± 0.1 | 0.565 |
| Lesion Length (mm) [Mean ± SD] | 191.1 ± 58.6 | 197.4 ± 62.5 | 0.351 |
| CTO Length (mm) [Mean ± SD] | 94.9 ± 77.4 | 106.8 ± 80.2 | 0.172 |
| Reference Vessel Diameter (mm) [Mean ± SD] | 3.1 ± 0.3 | 3.2 ± 0.3 | 0.201 |
| Total number of scaffolds used [Mean ± SD] | 6.2 ± 1.7 | 5.0 ± 1.5 | <0.001 |

At 1 and 2 years of follow-up, patients in the CLC group demonstrated a significantly higher rate of primary patency compared to the PLC group (Table 2). Specifically, 1-year primary patency favored complete lesion coverage coverage (79.2% vs. 64.4%; OR 2.10, 95% CI: 1.31–3.37, p = 0.002), a benefit that was sustained at 2 years (68.2% vs. 49.3%; OR 2.21, 95% CI: 1.27–3.83, p = 0.007). (figure 1 and 2). Similarly, at two years, there was a significantly lower rate of CD-TLR in patients receiving complete lesion coverage coverage. The CD-TLR rate was 20.1% for CLC patients compared to 31.4% for PLC patients (OR 0.55, 95% CI: 0.34–0.90, p = 0.020). The results of these primary and secondary endpoints did not change after adjusting for baseline and procedural characteristics (Table 2).

**Table 2.** Clinical & Anatomical Outcomes Stratified by Coverage Strategy.

| **Outcome** | **Full Coverage (N=283)** | **Partial/Spot Coverage (N=118)** | **Odds Ratio (95% CI)** | **P-Value** |
|---|---|---|---|---|
| 1-year primary patency | 224/283 (79.2%) | 76/118 (64.4%) | 2.10 (1.31 – 3.37) | 0.002 |
| 2-year primary patency | 131/192 (68.2%) | 36/73 (49.3%) | 2.21 (1.27 – 3.83) | 0.007 |
| Clinically driven TLR at two years | 57/283 (20.1%) | 37/118 (31.4%) | 0.55 (0.34 – 0.90) | 0.020 |
| Wound healing 1 year | 121/192 (63.0%) | 40/73 (54.8%) | 1.41 (0.81 – 2.43) | 0.260 |
| Wound healing 2 years | 144/192 (75.0%) | 48/73 (65.8%) | 1.56 (0.87 – 2.80) | 0.166 |
| Major amputation 2 years | 30/283 (10.6%) | 18/118 (15.3%) | 0.66 (0.35 – 1.24) | 0.237 |

**Figure 1:**
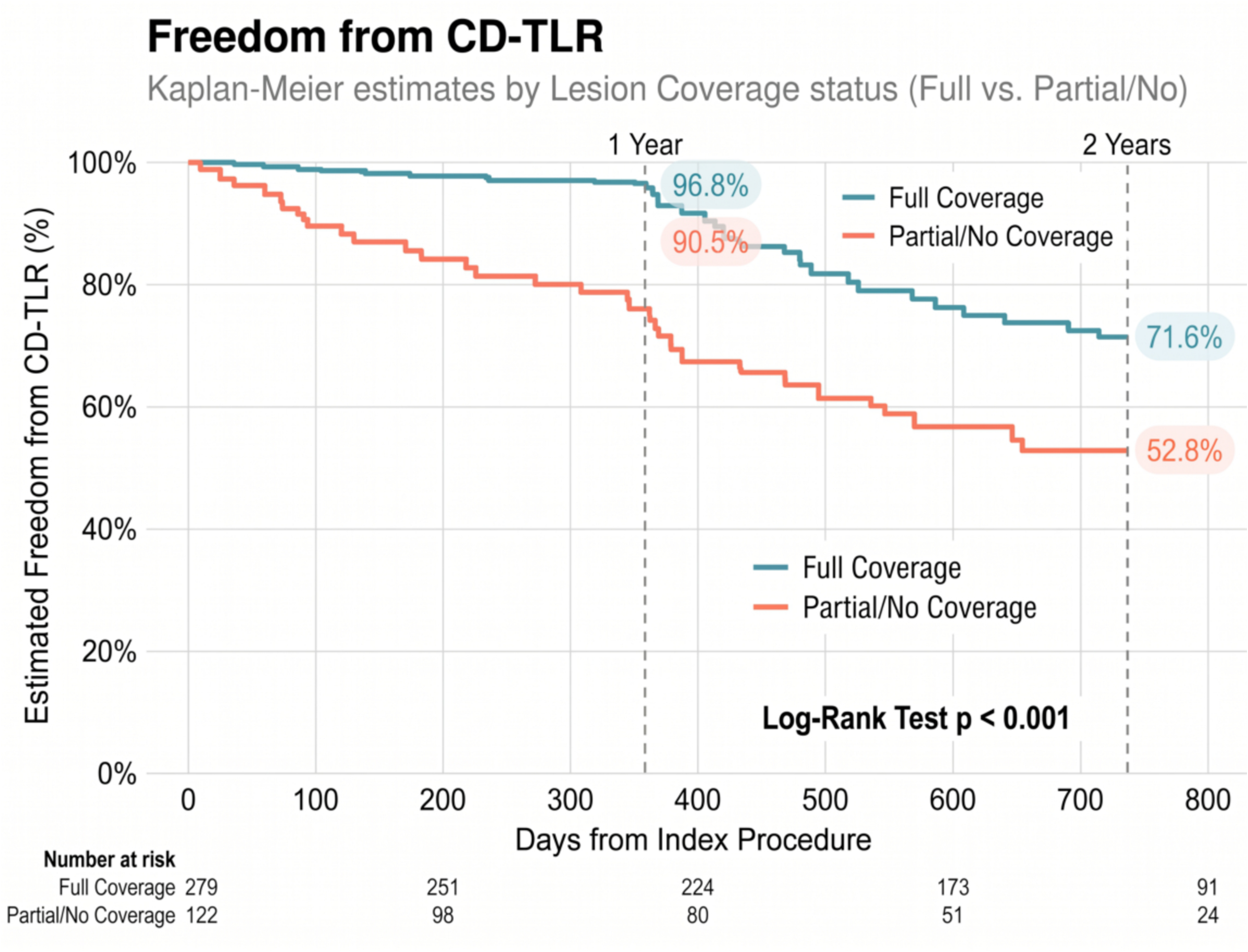
Kaplan-Meier Estimates of Freedom from CD-TLR {Full vs. Partial/No Coverage)

**Figure 2:**
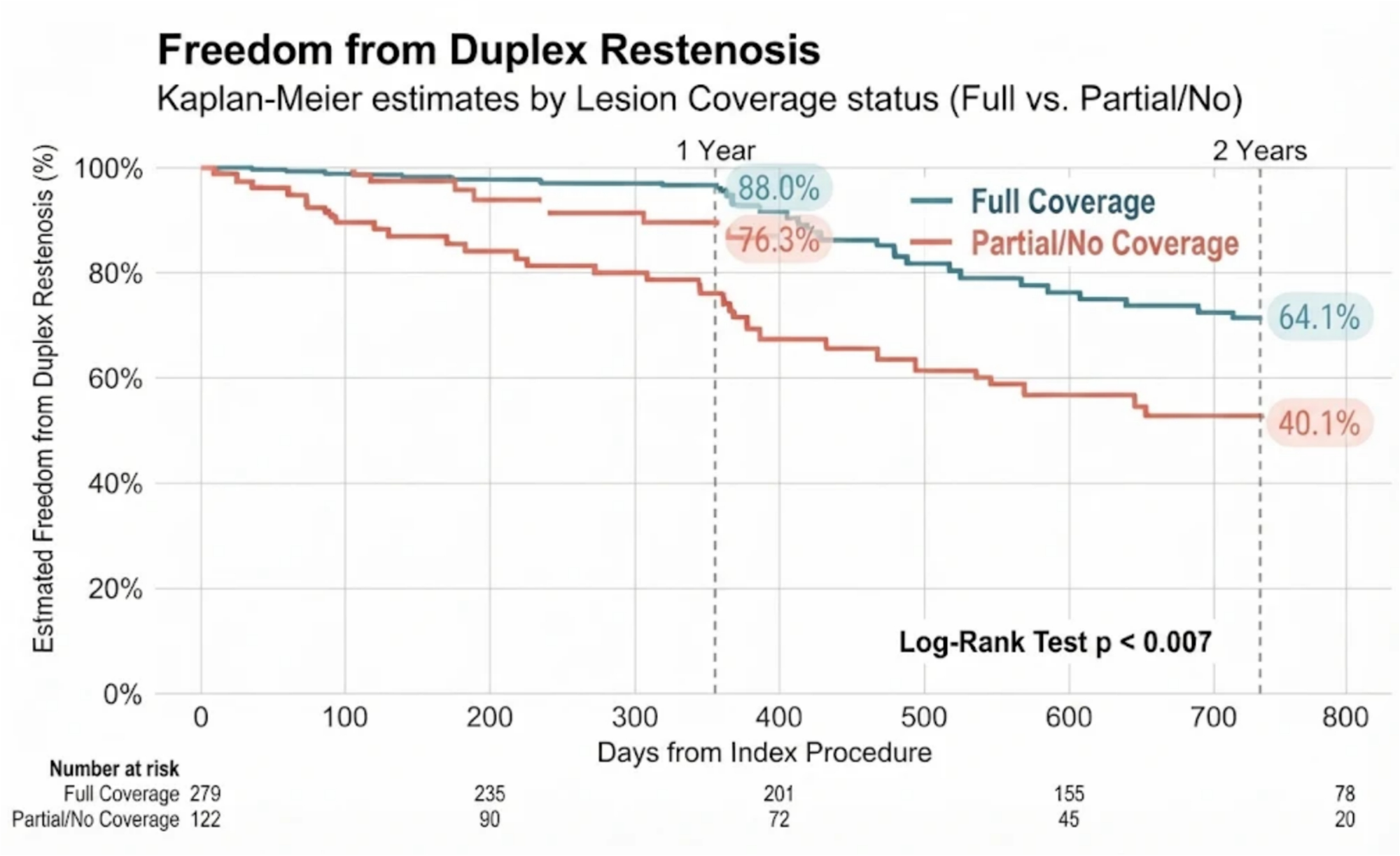
Kaplan-Meier Estimates of Freedom from Duplex Restenosis (Full vs. Partial/No Coverage)

Despite the significant improvements in patency and the reduction in repeat interventions, the higher patency did not translate into significantly improved tissue-level outcomes (Table 2). At one year post-intervention, the rate of complete wound healing was 63.0% for patients treated with CLC and 54.8% for those treated with PLC; while this represents a nominal difference, it did not achieve statistical significance (OR 1.41, 95% CI: 0.81–2.43, p = 0.260). This trend persisted through the two-year follow-up, with complete wound healing in 75.0% of the CLC group and 65.8% of the PLC group, and remained not statistically significant (OR 1.56, 95% CI: 0.87–2.80, p = 0.166).

At two years, the major amputation rate was 10.6% (30/283) in the complete lesion coverage cohort and 15.3% (18/118) in the partial lesion coverage cohort (OR 0.66, 95% CI: 0.35–1.24, p = 0.237).

## Discussion

The main findings of the present investigation are the following. First, CLC appears to be the predominant strategy at our center for CLTI patients. Second, CLC as compared to PLC has resulted in a significantly higher rate of primary patency and lower rates of CD-TLR at 1 and 2 years of follow-up. Third, despite the meaningful impact on primary patency and CD-TLR, both CLC and PLC have resulted in a comparable rate of wound healing and major amputation (figure 3).

**Figure 3:**
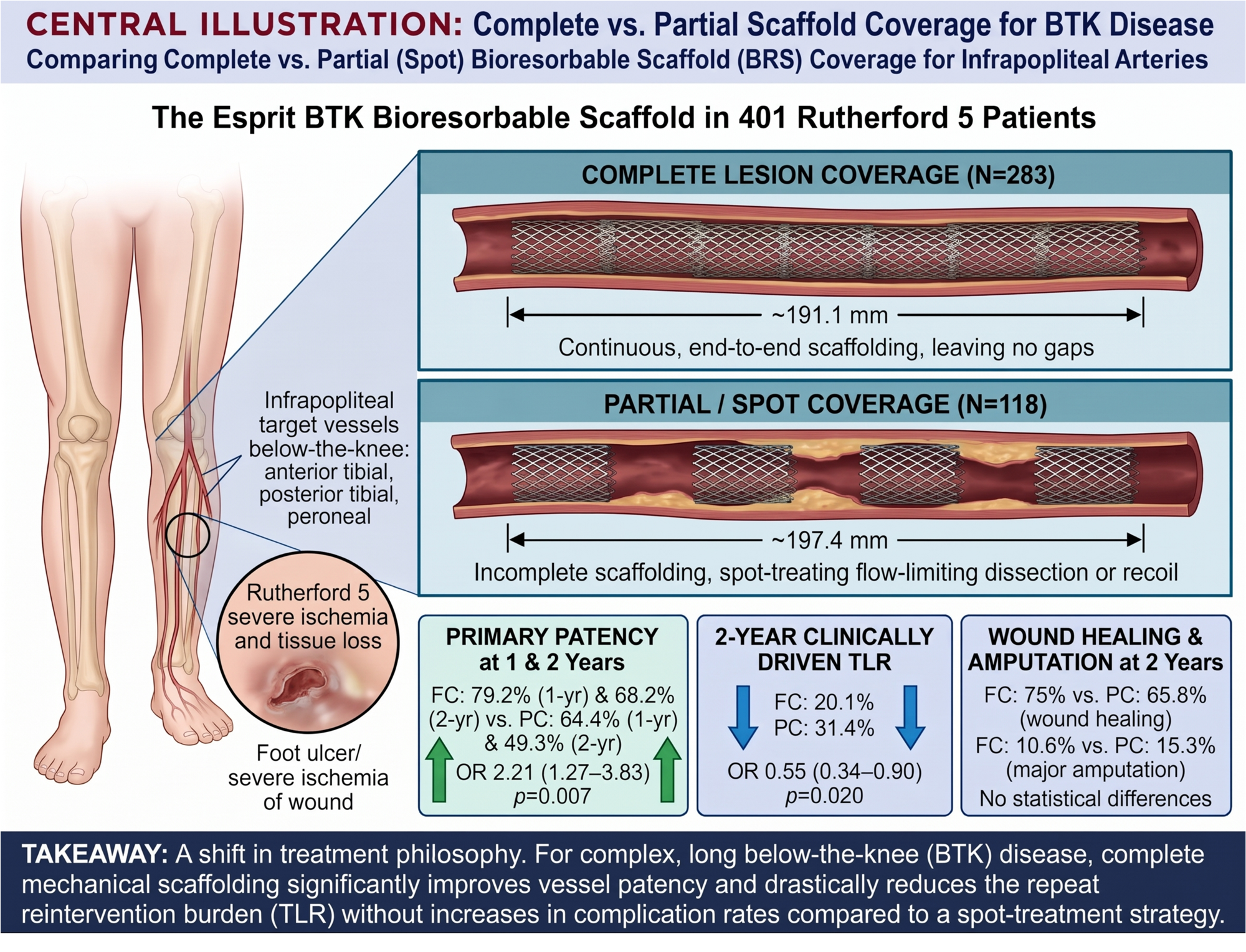
Complete vs. Partial (Spot) Esprit Scaffold Coverage in Rutherford 5 BTK Disease

The data demonstrate a profound benefit to complete lesion coverage in the endovascular management of chronic limb-threatening ischemia as compared to partial lesion coverage. By scaffolding the entirety of the diseased segment, interventionists may mitigate elastic recoil, dissections, deliver antiproliferative drug to limit neointimal hyperplasia, and optimize acute luminal gain across the entire lesion. In our cohort, complete lesion coverage coverage was associated with significantly higher primary target vessel patency at one year (OR 2.10, 95% CI: 1.31–3.37; p=0.002) and two years (OR 2.21, 95% CI: 1.27–3.83; p=0.007), and a lower rate of clinically driven target lesion revascularization compared to a partial lesion scaffolding strategy (OR 0.55, 95% CI: 0.34– 0.90; p=0.020). These findings suggest that, in long and complex real-world BTK lesions, complete lesion coverage may be preferable to partial coverage combined with adjunctive vessel preparation.

Contextualizing these outcomes requires acknowledging the unique severity of our registry. Our Esprit cohort represents an exceptionally complex, exclusively Rutherford 5 patient population (100% of the 401 patients) characterized by severe ischemic tissue loss and a remarkably long mean lesion length of 192.9 mm.While the Esprit bioresorbable scaffold is currently the only FDA-approved device in its class in the United States, emerging data are available for the MOTIV sirolimus-eluting bioresorbable scaffold (REVA Medical), which remains investigational. In the MOTIV European post-market pilot BTK trial, primary patency was 88.2% at 12 months, 81.7% at 24 months, and 80% at 36 months, with freedom from CD-TLR of 97% and 93% (17). These results were achieved in lesions averaging only 29.5 mm. In stark contrast, our complete lesion coverage Esprit cohort achieved a 1-year primary patency of 79.2% in lesions averaging over 191 mm in a universally severe, exclusively Rutherford 5 population.

Among drug-coated balloon BTK trials, the single-arm PRESTIGE trial is the only contemporary study identified that matches our disease severity, also reporting a 100% Rutherford 5 cohort with a comparable mean lesion length of 190 mm albeit in small sample size n=25 (18). Whereas PRESTIGE reported 12-month primary patency between 80% and 95% and high freedom from CD-TLR, our cohort’s 1-year primary patency of 74.8% and 2-year patency of 63.0%, alongside a 2-year clinically driven TLR rate of 23.4%, reflect the largest reported series of Rutherford category 5 patients with long lesions. Our data capture exceptionally long, complex disease architectures that are not represented in broader, less severe BTK studies.

Despite statistically significant improvements in primary patency associated with complete lesion coverage scaffolding, rates of limb salvage and major amputation remained comparable between the two cohorts, underscoring that tissue healing in Rutherford 5 CLTI depends not only on target-vessel patency but also on pedal runoff, angiosome-directed perfusion, and microvascular status (19–22). However, comparable amputation rates in the partial coverage group were accompanied by a significantly higher rate of repeat interventions. Complete lesion coverage may therefore be the preferred strategy, as it achieved comparable limb salvage with a lower reintervention burden. By reducing the need for target lesion revascularization, complete lesion coverage spares a highly comorbid patient population from cumulative radiation, repeated contrast exposure, procedural complications, and physiologic stress, and may reduce longitudinal healthcare costs. Ultimately, complete lesion coverage maximizes the anatomic durability of the endovascular approach, supporting its use as a primary strategy for vessel preservation before no-option salvage therapies such as transcatheter arterialization of the deep veins are required (23–25).

While the scaffold patency in the LIFE-BTK trial was impactful (12,13), the primary patency of the plain balloon angioplasty (PTA) control arm remained poor at 43.7% at one year and 41% at two years, despite a short mean lesion length of only 44.8 mm. In our study, the partial lesion coverage scaffold arm yielded a primary patency of 64.4% at one year and 49.3% at two years. While these outcomes are similar to the trajectory of the PTA strategy in the LIFE-BTK study, it is critical to note that our mean lesion lengths were more than four times greater. The ability of our partial coverage cohort to maintain these patency rates across such extensive disease may reflect procedural technique, including the utilization of advanced vessel preparation options that were not available during the LIFE-BTK trial, as well as strict adherence to procedural endpoints of less than 30% residual stenosis and the absence of flow-limiting dissections.

### Limitations

The present study should be interpreted with several limitations in mind. First, the present data were derived from a single-center experience from an academic medical center with a high procedural volume. Most proceduralists were proficient in managing patients with CLTI and using the Esprit scaffold. Second, due to the observational nature of the present study, potential unmeasured confounders might have affected the results. Third, we investigated solely patients at Rutherford stage 5. Inclusion of patients with more advanced disease, such as Rutherford 6, may have shown an impact on wound healing and potentially on the reduction of major amputation.

Furthermore, we investigated patients who presented with BTK disease only. As the percentage of DM was almost three-quarters of the entire study population, we cannot rule out microvascular disease playing a role in the neutral results with respect to wound healing and subsequently major amputation. Fourth, allocation to complete lesion coverage or partial coverage was at operator discretion, introducing potential selection bias, and outcomes were not adjudicated by an independent core laboratory or clinical events committee. These limitations make generalizability challenging and render the present study hypothesis-generating rather than conclusive. Further multicenter randomized clinical trials are warranted to confirm the findings obtained in the present study.

## Conclusions

In patients presenting with Rutherford Category 5 CLTI and extensive infrapopliteal disease, a strategy of complete lesion coverage with the Esprit bioresorbable scaffold was associated with vessel patency and reducing CD-TLR. Further studies are warranted to provide more evidence into the impact of complete lesion coverage versus partial lesion coverage scaffolding in patients with CLTI.

## Perspectives

### Competency in Medical Knowledge

In the endovascular management of complex infrapopliteal disease, achieving complete lesion coverage with bioresorbable scaffolds was associated with significantly higher primary patency and a lower burden of target lesion revascularization compared with a partial lesion coverage approach.

### Translational Outlook

Complete lesion coverage scaffolding may optimize patency in severe chronic limb-threatening ischemia. Future studies should focus on combined therapeutic strategies, integrating optimal scaffolding with enhanced adjunctive biologic or pharmacological treatments to maximize limb salvage.

## Data Availability

Data will be available upon reasonable request

## Abbreviations and Acronyms

ABI: ankle-brachial index
BTK: below-the-knee
CD-TLR: clinically driven target lesion revascularization
CLTI: chronic limb-threatening ischemia
CLC: complete lesion coverage
IFU: instructions for use
PC: partial coverage
PSVR: peak systolic velocity ratio
TLR: target lesion revascularization

